# How to measure physical activity in daily life? Comparing Garmin smartwatch data with self-reported Ecological Momentary Assessment

**DOI:** 10.64898/2026.12.08.26370005

**Authors:** Jikke C.G. Hesen, Codrin Mironiuc, Eva Vanbrabant, Yuliya Shapovalova, Gijs H. Goossens, Anne Roefs

## Abstract

Monitoring physical activity (PA) can help identify behavioral patterns and target areas for lifestyle change to meet PA guidelines. As compared to retrospective questionnaires, Ecological Momentary Assessment (EMA) has better ecological validity and does not suffer from retrospection bias. However, EMA can be burdensome for participants. Therefore, more studies are replacing EMA data with passive PA sensors, such as (commercial) wearables and accelerometers. Yet the degree of within-person agreement between these types of measurements is unclear, as well as which factors (e.g., type of activity, sex) influence this correspondence. In this study, we compared wearable (Garmin) data and EMA data on PA of 570 participants. Participants completed a three-week EMA protocol with eight surveys per day asking about PA under free-living conditions. Additionally, participants wore a Garmin Vivosmart collecting data on step count, activity-induced energy expenditure, and intensity minutes continuously. First, within-person correlations between these three Garmin PA-indices and self-reported PA (EMA) were estimated per participant across the three-week time series. Second, hierarchical linear regression models were used to investigate which variables predicted the strength of these within-person correlations. We found that exercise intensity, age, sex, and the type of PA influenced the degree of within-person association between EMA and Garmin data, with exact effects depending on the analyzed Garmin indicator. For example, activity-induced energy expenditure showed the strongest overall relationship with self-reported PA (EMA), with stronger associations in males than females. The association between Garmin-steps and EMA-data was higher among participants reporting more walking and lower among those reporting more cycling. The relationship between intensity-minutes and EMA-reported moderate-to-vigorous activity was weaker among participants reporting more light-intensity activities. These findings suggest that researchers need to evaluate critically which method is most suitable to measure the PA-component and potentially combine different methods for a comprehensive assessment of PA in daily life.

**Author summary:** Many individuals do not meet the requirements for physical activity and monitoring physical activity in daily life can encourage individuals to meet those requirements. While there are several methods available for monitoring physical activity, such as ecological momentary assessment and wearables, the correspondence between such measurements is often assumed, but rarely tested. Here, we monitor physical activity for three weeks in individuals using ecological momentary assessment and a Garmin smartwatch (Vivosmart) to test the association between these measurements and find predictors for the strength of this association at the within-person level. We specifically looked at the association between self-reported physical activity and three Garmin-indicators of physical activity: 1) steps, 2) activity-induced energy expenditure, 3) intensity minutes. We found that self-reported physical activity was most strongly associated with Garmin-measured activity-induced energy expenditure, though the association strength differed strongly between individuals. Additionally, we found that sex, age, type of activity reported and intensity of activity reported predicted the association between self-reported physical activity and Garmin indicator, with the effects varying depending on the indicator examined. Our study provides insight into the relationship between ecological momentary assessment of physical activity and wearable assessment of physical activity, and how this relationship varies between individuals.

## Introduction

Physical activity (PA) has proven beneficial for both mental and physical health [1, 2]. Unfortunately, most individuals do not meet the recommendations for PA, with recent evidence suggesting that one third of the global population does not meet the recommended level of PA [3].

Monitoring PA can be helpful in encouraging PA by identifying behavioral patterns of PA in daily life, targeting areas for change and tracking progress towards movement goals [4–6]. There are several methods available for monitoring PA [7, 8]. Oftentimes, self-report methods are used, such as validated questionnaires (e.g., the International Physical Activity Questionnaire (IPAQ) [9]), or single-item screening tools [10]. However, such retrospective screening tools are known to be subject to memory bias, which reduces measurement reliability [11, 12].

Ecological Momentary Assessment (EMA; i.e., intensive real-time data collection in a person’s natural environment) decreases the risk of memory bias by reducing the time window over which PA should be reported. Smartphone-based EMA can provide regular (e.g., 6-8 times per day for several weeks), structured, real-time self-reported estimates of PA in free-living individuals, which also increases ecological validity [13]. Still, EMA has its own methodological limitations. For example, answering beeps while exercising is often impossible or undesirable, and depending on the triggering scheme, EMA protocols can be burdensome for participants and bouts of PA may be missed if beeps remain unanswered [13, 14]. Moreover, PA is known to be overestimated by most individuals, while sedentary behavior is often underestimated [15, 16].

The wide availability of (commercial) wearables provides an objective alternative for PA monitoring with several methodological advantages. First, wearables allow for real-time PA measurements without interfering with the daily life of the individual [17]. Second, they provide quantitative objective estimates of PA that do not rely on memory or the individual’s interpretation of questionnaire items. Commercial devices perform well on measuring heart rate and step count when compared with standardized research wearables, such as accelerometers (e.g., ActiGraph) [18, 19]. Yet, validity studies have shown that devices can differ extensively in their estimates of moderate and vigorous physical activity (MVPA), both in laboratory settings and in free-living individuals, even between devices of the same brand [18, 20–22]. Additionally, the reliability of commercially-available devices using photoplethysmography in participants with higher BMI and darker skin tones is uncertain, though findings are inconsistent [18, 23].

Due to the methodological advantages of (commercial) wearables, self-report measures of PA are increasingly replaced by wearable reports of PA based on the assumption that both measure similar events. However, the agreement between wearable indicators of PA and self-reported PA is rarely investigated, nor is it clear what wearable indicator (e.g., step count, energy expenditure) corresponds best with self-reports of PA in free-living individuals. Though several studies have used step count to measure PA, step count may provide an incomplete measure of overall PA, as it does not reflect activities that involve little or no stepping, such as cycling. There is currently no gold standard for measuring PA with commercial wearables.

A few studies investigated the association between retrospective reports of PA and wearable data. For example, one study compared Fitbit data on calories burned and steps with one-time self-reported PA using validated questionnaires in older adults [24]. The authors found small to moderate correlations between these measurements, and took this as evidence that they do not measure the same construct. Similarly, another study found weak correlations between IPAQ results and Fitbit steps per day [25]. Finally, one study confirmed low agreement between non-commercial accelerometer data and self-reported PA in patients with breast cancer [26]. Because the self-report measures are singular and retrospective, and therefore subject to memory bias, the low correspondence between these measurements is unsurprising.

Higher agreement is expected between self-report and wearable report of PA when self-report is sampled frequently and over the same study period as wearable data collection. Yet studies comparing time series of self-report data on PA and wearable-reported PA over the same study period are scarce. One study investigated the agreement between daily diary reports of PA and wearable steps and found a fair agreement between these measures across people [27]. In another study, a high degree of agreement was observed between daily reports of PA and accelerometer data across sedentary endometrial cancer survivors participating in a structured PA program - which may have increased exercise awareness and therefore self-report accuracy [28].

A recent study found moderate within-person correlations between EMA-reported PA and accelerometry, but within-person association between the measurements varied depending on the EMA design (near-momentary reports or covering a larger time window) [29]. Additionally, PA was generally overreported in EMA reports compared to accelerometry data. These findings suggest that agreement between EMA-reported PA and wearable-recorded PA is generally moderate-to-strong within an individual. However, it is unclear to what extent and why this within-person agreement varies across individuals.

Therefore, in the present study we examined the within-subject relationship between self-reported PA (EMA) and three Garmin-recorded indicators of PA in a large sample over three weeks of smartphone-based EMA and commercial wearable measurements in free-living individuals. Additionally, we aimed to identify whether Garmin- and self-report-related factors may impact the agreement between the two measurements across participants.

Herewith, this study contributes to our understanding of how different measures of PA relate to one another and identifies factors that could induce measurement bias depending on the method used to assess PA in daily life.

## Results

### Study population

596 participants completed the EMA protocol. Nine participants were removed because there was no Garmin data available. Twelve participants were removed because they completed less than 50% of the surveys in the EMA study. Two participants were removed because they only had self-report and Garmin data available for one study day. One participant reported zero minutes of PA over the duration of the EMA study. Nine participants were excluded from the analyses including Garmin-recorded intensity minutes, because there were no intensity minutes recorded by their Garmin over the study period, leading to zero variance. As a result, sample sizes differed per analysis. A small number of observations were excluded because they were logically inconsistent (see **S1 Supporting information**). Sample characteristics per within-person correlation analysis are presented in **Table 1**.

**Table 1.**
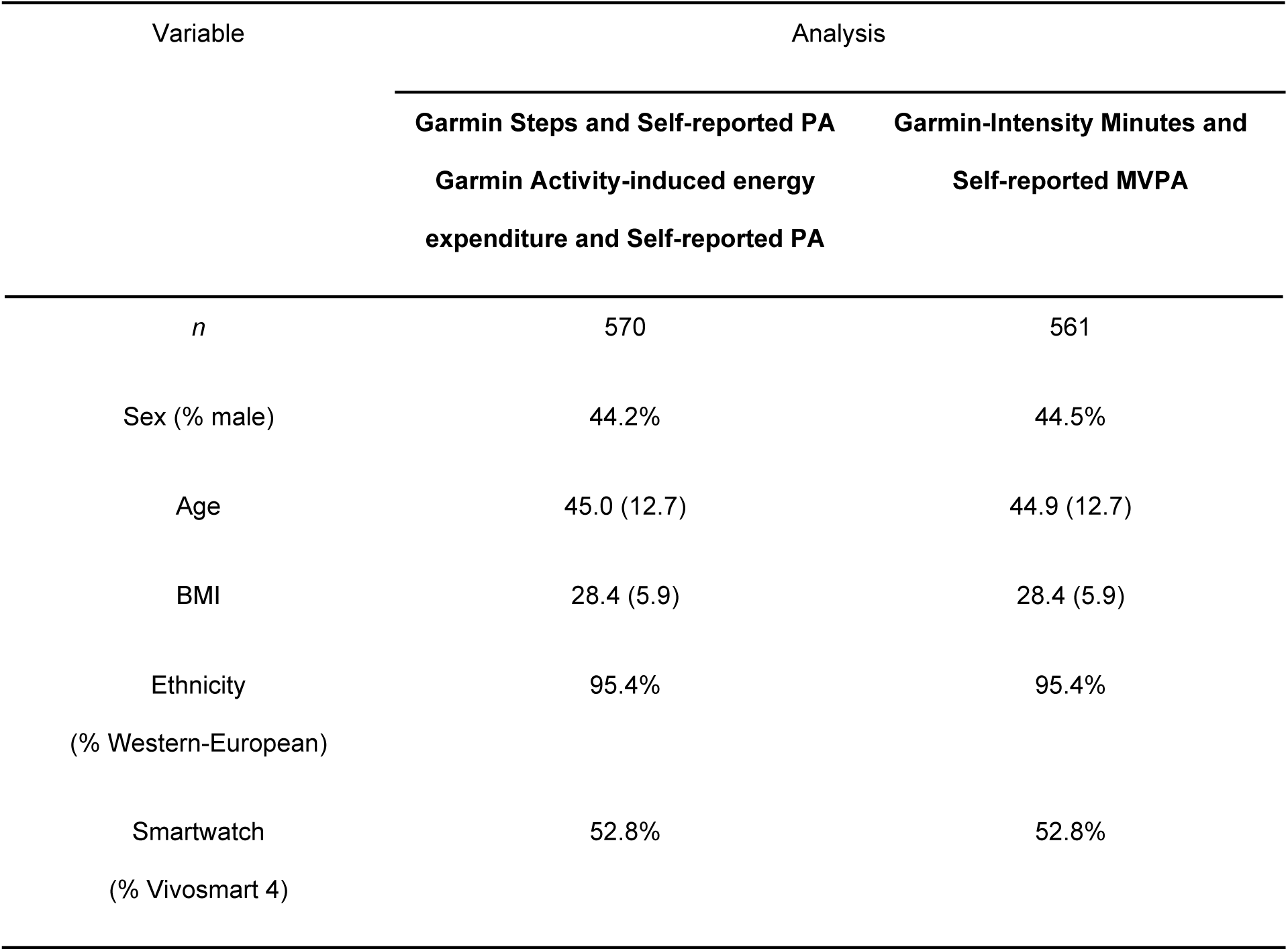
*Sample characteristics per within-person correlation analysis* BMI, body mass index; MVPA, moderate and vigorous physical activity; PA, physical activity

### Within-person associations between Garmin-reported PA and self-reported PA (EMA)

The results of the within-person correlation analyses are presented in **Table 2**. The mean within-person correlation was significant for all three within-person correlation analyses (i.e., 1) Garmin steps and self-reported PA (EMA), 2) Garmin activity-induced energy expenditure and self-reported PA (EMA), 3) Garmin intensity minutes and self-reported MVPA (EMA)).

**Table 2.** Results of the within-person correlation analyses organized per comparison between self-reported PA (EMA) and Garmin indicator

| **Comparison self-reported<br>PA with Garmin-derived:** | *r* range | % significant within-person correlations (*p* < 0.05) | mean *r* | *t* | *p* |
|---|---|---|---|---|---|
| Steps | *r<sub>min</sub>*= -0.53<br>*r<sub>max</sub>* = 0.97 | 52.8% | 0.49 | 33.5 | <0.001 |
| Activity-induced energy expenditure | *r<sub>min</sub>*= -0.28<br>*r<sub>max</sub>* = 0.97 | 58.9% | 0.53 | 37.5 | <0.001 |
| Intensity Minutes (only self-reported MVPA*) | *r<sub>min</sub>*= -0.68<br>*r<sub>max</sub>* = 1 | 43.9% | 0.43 | 25.8 | <0.001 |

*\*for the within-person correlations with Garmin-Intensity minutes, self-reported physical activity was filtered for activities with moderate and vigorous intensity (VAS > 33). PA, Physical activity; MVPA, moderate and vigorous physical activity.*

On average, the strongest within-person correlation was observed between self-reported PA and Garmin-recorded activity-induced energy expenditure (*r* = 0.53, *p* < 0.001). The magnitude and direction of the within-person correlations varied substantially across participants, with several participants demonstrating negative correlations between Garmin-recorded and self-reported PA (EMA) (**Fig 1**).

**Fig 1.**
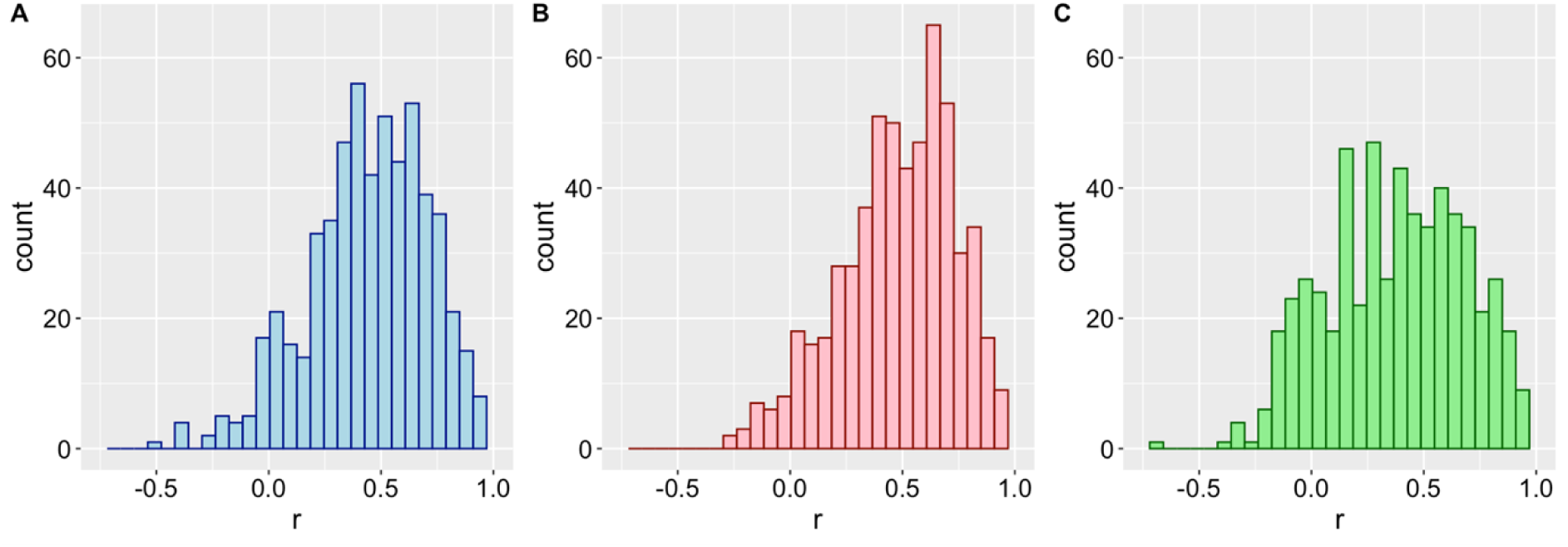
Distribution of within-person correlations per Garmin-self-report (EMA) comparison. A: Garmin daily steps and self-reported physical activity minutes. B: Garmin daily activity-induced energy expenditure and self-reported physical activity minutes. C: Garmin moderate and vigorous intensity minutes and self-reported moderate and vigorous intensity minutes.

### Predictor selection

The results of the univariate correlation analyses between Garmin- and EMA-report predictors and within-person correlations are presented in **Fig 2**. Seventeen predictors were significantly correlated with any of the within-person correlations. VIFs for several significant predictors were concerning (VIF > 10). Pearson correlations between predictor variables revealed highly correlated variables (*r* > 0.70), leading to the removal of several predictors from the regression model based on theory and variable specificity. These were: 1) total self-reported PA, 2) self-reported vigorous PA, 3) Garmin average heart rate, 4) minimum heart rate, 5) Garmin total intensity minutes.

**Fig 2.**
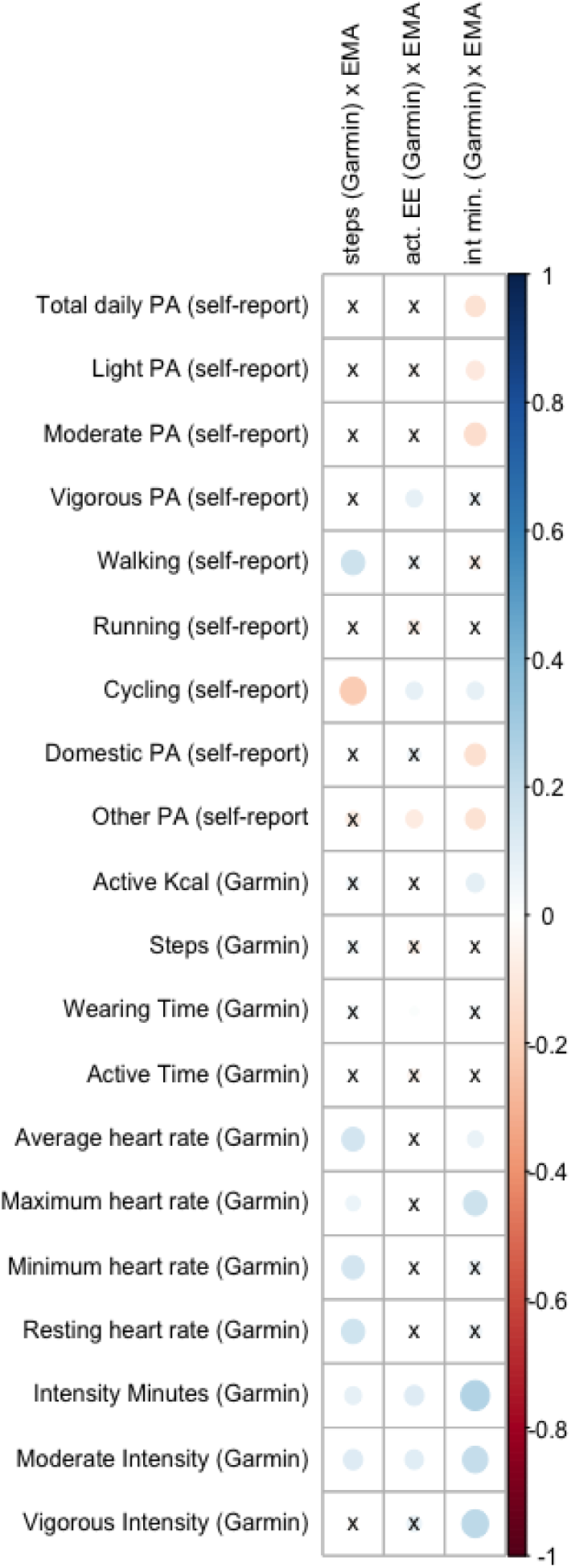
Correlation plot with the results of the univariate Pearson r correlations between predictor variables and the within-person correlations. Predictor variables are the participant means on day-level over the study period. Non-significant correlations (*p* > 0.100) are indicated with ‘x’. Blue indicates a positive correlation, while red indicates a negative correlation between parameters. The size of the circles indicates the effect size, where a larger circle indicates a larger effect. PA, physical activity; EMA, ecological momentary assessment; act. EE; activity-induced energy expenditure; int min., intensity minutes.

The final selection of predictors consisted of control variables and participant daily averages for 1) self-reported light intensity minutes, 2) self-reported moderate intensity minutes, 3) self-reported walking minutes, 4) self-reported cycling minutes, 5) self-reported domestic activities minutes, 6) self-reported minutes of PA in category ‘other’, 7) Garmin activity-induced energy expenditure, 8) Garmin wearing time, 9) Garmin maximum heart rate, 10) Garmin resting heart rate, 11) Garmin moderate intensity minutes, and 12) Garmin vigorous intensity minutes. The VIFs of the final set of predictor variables were acceptable (VIFs < 5).

### Predictors of the association between Garmin steps and self-reported PA (EMA)

Model 1 with only control variables (i.e., BMI, sex, ethnicity, age, smartwatch model) was not significant (*p* = 0.055) and explained 1.1% of the variance (**Table 3**). Model 2 with all predictors (see **Table 3** for an overview of all predictors) was significant (*p* < 0.001) and explained 8.9% of the variance. Model fit improved significantly from Model 1 to Model 2 (ΔF = 5.068, *p* < 0.001). Participants who reported more walking minutes had a stronger association between Garmin-recorded step count and self-reported PA (EMA) (*β* = 0.004, *p* < 0.001). Self-reporting more cycling minutes predicted weaker association between Garmin-steps and self-reported PA (*β* = -0.006, *p* < 0.001).

**Table 3.** Results of the hierarchical linear regression predicting the association between Garmin- steps and self-reported PA (EMA) (z-scores).c

| **Predictor** | **Model 1** | **Model 2** |
|---|---|---|
| ***Constant*** | 0.464*** | -0.004 |
| **Control variables** |  |  |
| BMI | 0.007* | 0.002 |
| Sex (Male) | -0.040 | 0.022 |
| Ethnicity (Western-European) | -0.126 | -0.123 |
| Age | 0.000 | 0.000 |
| Smartwatch model (Vívosmart 5) | 0.012 | 0.009 |
| **Self-report variables** |  |  |
| Light PA | - | -0.001 |
| Moderate PA | - | -0.001 |
| Walking | - | 0.004*** |
| Cycling | - | -0.006*** |
| Domestic PA | - | 0.000 |
| Other PA | - | 0.000 |
| **Garmin variables** |  |  |
| Activivity-induced energy expenditure | - | 0.000 |
| Wearing time | - | 0.000 |
| Maximum heart rate | - | 0.002 |
| Resting heart rate | - | 0.005 |
| Moderate intensity | - | 0.001 |
| Vigorous intensity | - | 0.005 |
| **Model statistics** |  |  |
| Adjusted R<sup>2</sup> | 0.011 | 0.090 |
| Delta adjusted R<sup>2</sup> | - | 0.079 |
| F | 2.218 (df = 5; 564) | 4.326*** (df = 17; 552) |
| Delta F<sup>2</sup> | - | 5.124*** |

*Values are standardized regression coefficients (β). Variables with ‘-‘ were not included as predictors in the respective model. N = 570. \* p<0.05; \*\* p<0.01; \*\*\* p<0.001. BMI, Body Mass Index; PA, physical activity; df, degrees of freedom.*

### Predictors of the association between Garmin activity-induced energy expenditure and self-reported PA (EMA)

Model 1 (i.e., BMI, sex, ethnicity, age, smartwatch model) was not significant (*p* = 0.096), and explained only 0.8% of the variance. Model 2 (i.e., all predictors) was significant (*p* = 0.006) and explained 6.1% of the variance (**Table 4**). Model fit improved significantly from Model 1 to Model 2 (ΔF = 2.185, *p* = 0.011). Males had a stronger association between Garmin activity-induced energy expenditure and self-reported PA than females (*β* = 0.079, *p* = 0.047). Additionally, self-reported time spent in domestic activities (*β* = 0.002, *p* = 0.025), such as cleaning and gardening, and more Garmin-recorded moderate intensity minutes (*β* = 0.002, *p* = 0.042) predicted a stronger association. Finally, a higher amount of Garmin-recorded activity-induced energy expenditure over the study predicted slightly weaker associations between Garmin activity-induced energy expenditure and self-reported PA (EMA) (*β* = -0.0002, *p* = 0.015).

**Table 4.** Results of the hierarchical linear regression predicting the association between Garmin activity-induced energy expenditure and self-reported PA (EMA) (z-scores).

| **Predictor** | **Model 1** | **Model 2** |
|---|---|---|
| ***Constant*** | 0.535*** | 0.229 |
| **Control variables** |  |  |
| BMI | -0.0004 | 0.001 |
| Sex (Male) | 0.035 | 0.079* |
| Ethnicity (Western-European) | -0.104 | -0.108 |
| Age | 0.003* | 0.001 |
| Smartwatch model (Vívosmart 5) | 0.010 | -0.005 |
| **Self-report variables** |  |  |
| Light PA | - | -0.001 |
| Moderate PA | - | -0.002 |
| Walking | - | 0.002 |
| Cycling | - | 0.003 |
| Domestic PA | - | 0.002* |
| Other PA | - | 0.000 |
| **Garmin variables** |  |  |
| Activivity-induced energy expenditure | - | -0.0002* |
| Wearing time | - | 0.000 |
| Maximum heart rate | - | 0.000 |
| Resting heart rate | - | 0.002 |
| Moderate intensity | - | 0.002* |
| Vigorous intensity | - | 0.003 |
| **Model statistics** |  |  |
| Adjusted R<sup>2</sup> | 0.008 | 0.032 |
| Delta adjusted R<sup>2</sup> | - | 0.024 |
| F | 1.882 (df = 5; 564) | 2.110** (df = 17; 552) |
| Delta F<sup>2</sup> | - | 2.185* |

*Values are standardized regression coefficients (β). Variables with ‘-‘ were not included as predictors in the respective model. N = 570. \* p<0.05; \*\* p<0.01; \*\*\* p<0.001. BMI, Body Mass Index; PA, physical activity; df, degrees of freedom.*

### Predictors of the association between Garmin-Intensity Minutes and self-reported MVPA (EMA)

Because z-scores of perfect correlations (*r* = 1) result in infinite values, which cannot be used in a regression analysis, one participant was removed from this analysis. The final sample size was therefore 560 participants. Model 1 (i.e., BMI, sex, ethnicity, age, smartwatch model) was not significant (*p* = 0.064), and explained 1.0% of the variance. Age positively predicted the association between Garmin intensity minutes and self-reported MVPA in model 1 (*β* = 0.003, *p* = 0.020) (**Table 5**).

**Table 5.** Results of the hierarchical linear regression predicting the association between Garmin-intensity minutes and self-reported moderate and vigorous PA (EMA) (z-scores).

| **Predictor** | **Model 1** | **Model 2** |
|---|---|---|
| ***Constant*** | 0.211 | -0.688 |
| **Control variables** |  |  |
| BMI | 0.001 | 0.002 |
| Sex (Male) | 0.057 | 0.081 |
| Ethnicity (Western-European) | 0.021 | 0.005 |
| Age | 0.003* | 0.005** |
| Smartwatch model (Vívosmart 5) | 0.028 | 0.003 |
| **Self-report variables** |  |  |
| Light PA | - | -0.002** |
| Moderate PA | - | -0.003** |
| Walking | - | 0.002 |
| Cycling | - | 0.002 |
| Domestic PA | - | -0.001 |
| Other PA | - | 0.001 |
| **Garmin variables** |  |  |
| Activivity-induced energy expenditure | - | 0.000 |
| Wearing time | - | 0.000 |
| Maximum heart rate | - | 0.006** |
| Resting heart rate | - | 0.002 |
| Moderate intensity | - | 0.003** |
| Vigorous intensity | - | 0.006** |
| **Model statistics** |  |  |
| Adjusted R<sup>2</sup> | 0.01 | 0.14 |
| Delta adjusted R<sup>2</sup> | - | 0.13 |
| F | 2.10 (df = 5; 554) | 6.11*** (df = 17; 542) |
| Delta F<sup>2</sup> | - | 7.653 *** |

*Values are standardized regression coefficients (β). Variables with ‘-‘ were not included as predictors in the respective model. N = 560. \* p<0.05; \*\* p<0.01; \*\*\* p<0.001. BMI, Body Mass Index; PA, physical activity; df, degrees of freedom.*

Model 2 (i.e., all predictors) was significant (*p* < 0.001) and explained 13.5% of the variance. Model fit significantly improved from Model 1 to Model 2 (ΔF = 7.653, *p* < 0.001). Age remained a significant predictor of a stronger association between Garmin intensity minutes and self-reported MVPA (*β* = 0.005, *p* = 0.010). Additionally, Garmin-recorded maximum heart rate (*β* = 0.006, *p* = 0.005), Garmin-recorded moderate intensity minutes (*β* = 0.003, *p* = 0.003), and Garmin-recorded vigorous intensity minutes (*β* = 0.006, *p* = 0.004) predicted a stronger association. Self-reporting more light (*β* = -0.002, *p* = 0.009) and moderate intensity PA (*β* = -0.003, *p* = 0.006) predicted a weaker association between Garmin-intensity minutes and self-reported MVPA.

## Discussion

The present study demonstrated that Garmin-recorded activity-induced energy expenditure is, on average, quite strongly correlated with self-reported PA (EMA). However, there is large interindividual variability in the strength of the relationships between all three Garmin indicators of PA and self-reported PA (EMA). Thus, our data indicate that Garmin measures of PA are not equivalent with self-reported PA, and suggest that these measures capture different aspects of PA. Furthermore, we identified several significant predictors of the strength of the within-person correlations between Garmin- and self-reported PA, although the observed effects were generally small, and the models explained only a limited proportion of the variance in within-person correlations. Moreover, the significant predictors differed per Garmin indicator of PA. Together, our findings show that it is important to critically evaluate which method is most suitable to measure the PA-component of interest, and that a combination of different methods is required for a comprehensive assessment of PA in daily life.

For the association between Garmin-recorded steps and self-reported PA (EMA), participants who reported more walking activities over the study period showed stronger EMA-Garmin correspondence, whereas self-reporting more cycling activities was related to weaker EMA-Garmin correspondence. This is in line with studies that found that wearable devices perform well on reporting walking activities [20–22, 30]. It is also conceptually plausible that Garmin step count does not capture activities unrelated to step movements. Since many studies use wearable step count to objectively record PA, it is important to consider that such wearable reports may be biased towards certain types of PA that do not capture the full range of PA. If the aim is to capture a broader range of PA, supplementing step count measures with self-reported PA may be useful.

For the association between Garmin-recorded activity-induced energy expenditure and self-reported PA (EMA): being male, self-reporting more domestic activities, and having more Garmin-recorded moderate intensity minutes predicted a stronger EMA-Garmin correspondence, whereas having more Garmin-recorded activity-induced energy expenditure over the study period was related to a weaker association. Garmin devices calculate the activity-induced energy expenditure based on age, sex, weight, height, activity level, type of activity, and heart rate [31]. One possible explanation for the sex effect is that activity-induced energy expenditure is generally higher in men compared to women, due to higher body weight and muscle mass [32]. Consequently, the threshold for activity to be registered as activity-induced energy expenditure could be higher in women compared to men, which may result in an underrepresentation of PA by Garmin-recorded activity-induced energy expenditure in women compared to men. Interestingly, however, BMI was not significantly related to the association between Garmin activity-induced energy expenditure and self-reported PA (EMA). This may be explained by the fact that BMI is not an optimal indicator of body composition [33]. Furthermore, recent reviews found that Garmin devices tend to overestimate activity-induced energy expenditure [22, 34], and both over- and underestimate activity-induced energy expenditure for domestic activities specifically depending on the device used, though the Vivosmart 4 and 5 were not reviewed [35].

The association between Garmin-recorded Intensity Minutes and self-reported MVPA was stronger with higher age, higher maximum heart rate, and higher values for Garmin-predictors of exercise intensity. The association was weaker with more self-reported light- and moderate-intensity activity. Intensity minutes are determined by heart rate compared with resting heart rate or steps per minute if heart rate information is unavailable (only moderate intensity minutes) [36]. This is consistent with our finding that maximum heart rate was positively related to the association between Garmin-derived and EMA-reported intensity minutes. A higher maximum heart rate may increase the difference between maximum and resting heart rate, potentially facilitating more accurate classification of activity intensity. Additionally, intensity minutes are calculated based on age, weight, and height [36]. Since self-reported light PA is not reflected in this measure of correspondence, it is plausible that participants who self-report more light PA show weaker associations between intensity minutes and self-reported MVPA. The negative association with self-reported moderate-intensity PA is unexpected, but may reflect overestimation of activity intensity by participants, resulting in a discrepancy between self-reported moderate intensity activities and the moderate intensity minutes recorded by the Garmin device.

Interestingly, the smartwatch model used was not a significant predictor in any of the regression analyses. This is surprising, because previous studies report considerable differences between device performances [22, 36]. Moreover, despite limited differences in the metrics between Vivosmart 4 and 5, the Vivosmart 4 holds a 10-minute threshold for step count or heart rate to earn intensity minutes, whereas the Vivosmart 5 has no duration threshold [36]. It is therefore likely that the Vivosmart 5 records more intensity minutes than the Vivosmart 4, possibly affecting EMA-Garmin association. Another difference is that the Vivosmart 4 measures floors climbed, whereas the Vivosmart 5 does not [37, 38].

Furthermore, the finding that BMI was not significantly related to Garmin-EMA correspondence in any of the analyses was unexpected. One study showed that a higher BMI can disrupt the photoplethysmography signal in commercial wearables, such as the Garmin Vivosmart 4 and 5 [23]. Such a signal disruption could affect the amount of PA registered by the Garmin device, thereby affecting the EMA-Garmin correspondence.

Moreover, previous studies demonstrated a relationship between BMI and overreporting of PA, although findings are inconsistent. Some studies found that participants with a higher BMI overreport PA compared to ‘objective’ measurements of PA, especially in studies using retrospective surveys [39–41], while others show overreporting of PA in individuals with lower BMI [42, 43].

The strengths of the present study are the large sample size, that equally represents both sexes and which comprises a wide range of age and body weight, and the intensive longitudinal study design, increasing the ecological validity of our data. Nevertheless, several limitations should also be acknowledged. First, self-reported PA was measured over the previous two hours, meaning that, if participants missed a survey, bouts of PA may not have been reported. Additionally, no surveys were triggered after 10:00 pm, meaning that PA during the night was not reported. In contrast, the Garmin devices measured PA continuously. Second, self-reported PA duration was measured on an ordinal scale, meaning that participants did not report the exact number of PA minutes, hampering exact comparisons between Garmin reports and self-report. Whereas this would not impact the direction of the within-person correlation, correlation strength is likely impacted by this methodological decision. Third, with commercial devices such as Garmin smartwatches, researchers do not have access to the raw data but rather to already heavily preprocessed products of an elusive algorithm. This makes it difficult to grasp exactly what these metrics are based on. Finally, because measurements were conducted in free-living participants, it cannot be ruled out that participants changed settings, changed the position of their watch on their wrist, or otherwise interfered with the measurements, despite extensive in-person instructions at the start of the study.

Taken together, the present study demonstrated that, on average, Garmin-recorded activity-induced energy expenditure is the most useful Garmin indicator for capturing a diverse range of self-reported PA at various intensity levels, especially in males. Garmin steps and Garmin intensity minutes are more appropriate for capturing specific types of exercise, namely activities related to stepping movements (e.g., running or walking) and activities performed with vigorous intensity, respectively. It should be emphasized that this study is not a validity study of PA measures. To make claims about measurement validity, both assessment methods should have been tested against standardized reference methods for PA. Therefore, these results do not argue for one method over another. Instead, based on these findings, it is recommended that researchers critically evaluate which method or combination of methods can best be used to measure the PA of interest. Future studies should inform which factors influence the reliability and validity of objective and subjective measurements of PA, thus contributing to our understanding of the bias of methodological decisions affecting research outcomes.

## Materials and Methods

### Ethical considerations

This study used data from the *The End of Average* study. Details on the study protocol and methods have previously been described in detail [44]. This paper only reports the methods that are relevant to the current analyses. All participants signed an informed consent form before participation, and the study was approved by the local Medical Ethical Committee (MUMC+, NL81710.068.23). The research protocol and rationale of *The End of Average* study have been preregistered on AsPredicted (https://aspredicted.org/mtc6-kcht.pdf) before the start of data collection. The analysis plan related to the present study has also been preregistered (https://aspredicted.org/zt9799.pdf) before data analyses were initiated.

### Participants

596 adults (aged 18-65) with a BMI ≥ 18.5 kg/m^2^ (range 18.8-50.6 kg/m^2^) from *The End of Average study* completed the EMA protocol described below. Eligibility criteria relevant to this study included (1) Dutch-speaking, (2) in possession of a smartphone and able to respond to frequent phone notifications, (3) ability to wear a smartwatch for three weeks consecutively, (4) no physical disability. Eligibility criteria were checked upon registration for the study with an online screening form and checked again telephonically before scheduling an appointment for a visit to the research facility.

### Procedure

Upon arrival at the research facility, participants were given time to ask questions before signing the informed consent form. Anthropometrics were measured by a trained researcher according to standardized protocol. At the end of the visit, the EMA application and smartwatch were set up together with a researcher.

#### Ecological Momentary Assessment

The Avicenna Research [45] smartphone application was installed on the participant’s smartphone, and notification settings were checked. The participant was asked to complete two practice surveys in the presence of a researcher to ensure that participants understood the EMA items. The EMA study was set up to start the morning after the visit to the research center. EMA data collection took exactly 21 days, and participants received eight lifestyle surveys per day. The lifestyle surveys were triggered pseudorandomly, between 7:30 am and 10:00 pm, approximately every two hours (minimum 1.5 hours, maximum 2.5 hours). Upon receiving a notification that there was a survey available, participants had thirty minutes to complete the survey before it would expire.

Each lifestyle survey contained items about PA performed over the previous two-hour window. First, participants were asked to indicate, on a six-category ordinal scale, how long they had been physically active (0 minutes, less than 15 minutes, 15–30 minutes, 30–60 minutes, 60–90 minutes, or more than 90 minutes). If participants had reported being physically active for more than 0 minutes, participants were asked to indicate what/which kind(s) of activity they had performed using pre-defined categories (i.e., walking, running, cycling, strength training, cardio training, gardening, cleaning, swimming, ballsports/teamsports). Alternatively, if these categories were not applicable, participants could choose ‘other’ and provide a brief description of the activity using a text box. For each indicated activity, participants answered on a visual analogue scale (VAS; 0 - 100) how intensive that activity was. Activity-specific intensities were then categorized according to VAS scores (light: VAS < 33; moderate: VAS 33-66; vigorous: VAS > 66). The sequence of items is depicted in **Fig 3**.

**Fig 3.**
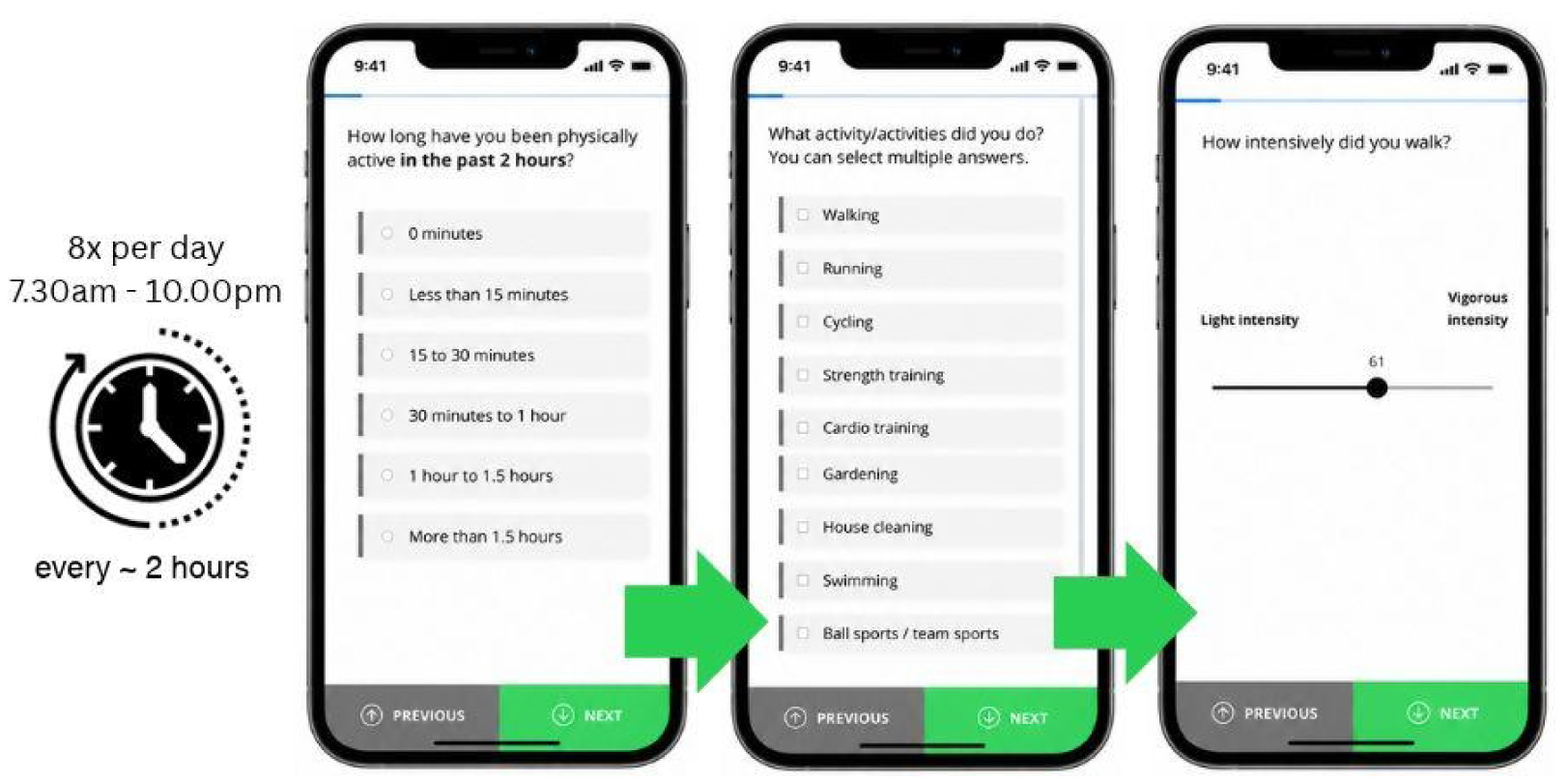
Sequence of EMA-items on physical activity. Original items were in Dutch.

Compliance with the EMA protocol was checked daily. If a participant’s compliance dropped below 65% from Monday to Thursday (i.e., less than 65% of surveys were completed), the participant received verbal encouragement via email and phone notifications to complete more surveys. On Friday, a 70% cut-off was used. If compliance did not improve, the participant was phoned to discuss potential issues with the application and reasons for low compliance. Participants with compliance less than 50% were not included in the current analyses (*n* = 12), because the limited self-report data was considered an incomplete representation of their actual PA.

#### Smartwatch

A Garmin Vivosmart 4 or 5 was set up together with the participant at the end of the visit. The smartwatch settings and related Garmin Connect app were personalized in accordance with the measurements of height and body weight taken by a trained researcher earlier. The participant was instructed not to change any settings during the study duration, nor were they allowed to manually indicate if they were performing an activity (e.g., running) in the menu of the smartwatch. The participant was instructed to wear the smartwatch for 3 weeks continuously (synchronous with the EMA data collection), also during the night, and to only take the watch off for charging. Participants were asked to charge the device during times of inactivity, but not during sleep to prevent large chunks of missing data. Participant data was collected with a pseudonymized Garmin Connect account and securely stored on Maastricht University’s data server.

### Data analysis

Statistical analyses were performed in R (version 4.6.0) and Rstudio, while the extraction of Garmin data was done in Python (version 3.11.4) [46–48]. The R packages used for the statistical analyses and the Python packages used to extract the Garmin data are reported in **S2 Supporting Information**.

#### Data preprocessing

The EMA data were filtered for beeps that reported PA. The duration categories were converted to numerical values using the midpoint of each interval (0 minutes, less than 15 minutes, 15–30 minutes, 30–60 minutes, 60–90 minutes, and more than 90 minutes), resulting in values of 0, 7.5, 22.5, 45, 75, and 105 minutes, respectively. For the open-ended category of more than 90 minutes, 105 minutes was assigned by extending the preceding 30-minute interval and using its midpoint. Since activity-specific durations were not reported, total PA duration per prompt was divided equally across all reported activities. The estimated minutes per activity were assigned to light, moderate, or vigorous intensity based on the activity-specific VAS intensity score. An extensive description of these steps can be found in **S1 Supporting Information**. Then, per participant and per study day, the number of PA minutes was summed to obtain the daily total PA. To establish the association between Garmin moderate and vigorous intensity minutes and self-reported PA, EMA data was filtered for activities with moderate and vigorous intensity (i.e., VAS > 33) to be conceptually comparable.

Garmin data were filtered for the period that the participant was following the EMA protocol. Since the EMA protocol lasted three weeks, ideally, each participant would have 21 observations (i.e., study days) with both EMA and Garmin data. Data regarding ‘moderate intensity duration in seconds’, ‘vigorous intensity duration in seconds’, ‘step count’ and ‘active kilocalories’ were extracted per participant from the daily Garmin reports. Moderate- and vigorous-intensity durations were converted to minutes and summed to create a single variable representing total moderate-to-vigorous intensity minutes.

Between-person outlier analyses were performed to check for extreme values in the dataset. Data points that were considered physically unrealistic were excluded from the analysis. One participant who self-reported extremely high levels of PA (> 6.6 hours of PA), which were not reflected in any of the Garmin reports, was excluded from all analyses. Additionally, several observations were removed that showed extreme cases of PA, i.e., > 5000 activity-induced kilocalories expenditure per day (*n* = 6), and > 730 intensity minutes per day (*n* = 1).

#### Within-person correlations

Within-person correlations were calculated using the Pearson correlation coefficient at the participant level between 1) Garmin daily total steps and daily total EMA-reported PA, 2) Garmin daily total activity-induced energy expenditure and daily total EMA-reported PA, and 3) Garmin daily total intensity minutes and daily total EMA-reported moderate and vigorous PA (MVPA) [49]. To test whether the mean of the within-person correlations was different from zero, a t-test against zero was performed on Fisher z-transformed within-person correlations. To derive the mean within-person correlation, the mean Fisher z-value was then inverse-transformed to a correlation coefficient (*r*).

Sensitivity analyses (see results in **S1 Table, S2 Table, S3 Table**) with strict, medium and liberal thresholds for the number of missing and zero observations per participant were conducted to determine the effect of missing observations or zeros on the strength of within-person correlations. These thresholds were determined by the distribution of zeros and missing data per variable. The impact of removing participants with missing and zero observations on the mean within-person correlation was negligible. Therefore, all participants with at least two valid observations were retained in the analysis. The smallest number of valid observations per participant was 3 (*n* = 1). Note that for most participants in our sample, data were available for all 21 study days. The proportion with 21 valid data points varied slightly across analyses: 88.2% for Garmin steps, 87.5% for Garmin activity-induced energy expenditure, and 88.4% for Garmin intensity minutes, each compared with self-reported PA (EMA).

Cook’s distance was used to identify influential observations in the within-person correlations (see **S4 Table**). Observations with Cook’s distance greater than 1 were considered potentially influential. Overall, less than 2% of all data points were considered influential. Removing these data points had virtually no impact on the mean of within-person correlations. Therefore, all data points were retained in the analysis.

#### Hierarchical linear regression analysis

Hierarchical linear regression analyses were performed to determine the effect of demographic factors, Garmin-related factors and self-report factors on within-person correlation strength between EMA- and Garmin-reports of PA (see **Fig 2** for an overview of all variables). Three hierarchical regression analyses were performed, predicting within-person associations between 1) Garmin daily step count and daily total self-reported PA, 2) Garmin daily activity-induced energy expenditure and daily total self-reported PA, and 3) Garmin daily intensity minutes and daily total self-reported MVPA.

Predictor variables were first calculated at the participant level, meaning that for Garmin- and self-report variables, the time-series were collapsed into an average value per participant. Next, between-person correlations were computed between the within-person correlations and the predictor variables. Only predictor variables that were (trend)significantly correlated with the within-person correlations (*p* < 0.100) were selected for inclusion in the hierarchical regression model. The same predictors were added in all regression models for comparability. Therefore, if a predictor was only significantly correlated with one of the within-person correlations, the predictor would still be added in the other regression models.

In step 1 of the hierarchical regression model, age, sex, BMI, ethnicity, and smartwatch model were added to the regression model. In step 2, all other predictors were added to the model. The assumption of (multi)collinearity was checked by computing correlations between predictors in the model, and checking the variance inflation factors (VIF). Potential multicollinearity was assessed by checking 1) correlations between predictors and 2) variance inflation factors (VIFs). Predictors with correlations of *r* ≥ 0.7 or VIF > 5 were flagged for further evaluation, and overlapping predictors were removed from the model.

## Data Availability

The data and accompanying code supporting the findings of this study are available from the corresponding author upon reasonable request, and will be made available in Zenodo.

## Acknowledgements

The authors thank Charlie Bonnemayer for his technical assistance with the Garmin smartwatch data collection and storage, and Suzan Jordan for her assistance with participant recruitment and data collection.

## Supporting Information

S1 Supporting information. R and Python packages

S2 Supporting information. Description of the preprocessing steps assigning intensity scores to EMA-reported activities

S1 Table. Results of the sensitivity analyses: Garmin steps and EMA PA

S2 Table. Results of the sensitivity analyses: Garmin activity-induced energy expenditure and EMA PA

S3 Table. Results of the sensitivity analyses: Garmin intensity minutes and EMA MVPA

S4 Table. Results of the sensitivity analyses: Cook’s distance

## Notes

### Competing Interest Statement

The authors have declared no competing interest.

### Clinical Trial

Data used in this article was from a study that was registered on Research with Human Participants (CCMO) in the Netherlands under the reference NL-OMON53868 on August 21st, 2023.

### Clinical Protocols

https://link-springer-com.mu.idm.oclc.org/article/10.1186/s13063-026-09983-y

### Author Declarations

This study was approved by the local Medical Ethical Committee (MUMC+, NL81710.068.23)

